# A 1D Ultrasound Database for Predictive Analytics of Fetal Health

**DOI:** 10.64898/2026.12.08.26369983

**Authors:** Sepideh Nikookar, Alireza Rafiei, Audrey Weigle, Johann Vargas-Calixto, Suchitra Chandrasekaran, Edlyn Ramos, Peter Rohloff, Reza Sameni, Nasim Katebi, Matthew A. Reyna, Gari D. Clifford

## Abstract

Accurate fetal assessment is fundamental to prenatal care. In particular, gestational age (GA) is a key piece of information that grounds all other analyses in pregnancy. Despite this, in many low-resource settings, GA remains unknown or uncertain because ultrasound imaging is unavailable or difficult to access. Low-cost handheld one-dimensional Doppler ultrasound (1D-DUS) devices are already used by community health workers and midwives to monitor the fetal heart (FHR), and the signals they record change throughout pregnancy. However, analysis of FHR is extremely limited, and ignores the richness of the underlying ultrasound signal. We present a novel AI-ready database of raw fetal 1D-DUS recordings from diverse sources, with associated end-points and signal quality labels from multiple experts. In addition, we present a novel temporally-optimized metric that compensates for the higher prevalence of recordings in the middle of the third trimester, and emphasizes the increased clinical importance (and difficulty) of assessment earlier in pregnancy.

Singleton pregnancies were collected prospectively in two cohorts, in rural Guatemala and in Georgia, USA, with repeated study visits after 14 weeks of gestation, recordings from two handheld devices with different transducer frequencies at every visit, and reference GA established by clinical ultrasound. The paper describes how the data were collected, how recording quality was assessed, and how the data were prepared and validated for a public competition: The PhysioNet/Kaggle Challenge 2026–2027: Estimating fetal gestational age from handheld 1D Doppler ultrasound. The public release of these data is intended to support the development of methods that could bring reliable pregnancy dating and other Doppler-based health analytics to settings without access to ultrasound imaging technology.

## 1 Introduction

Maternal and neonatal health remains a major global concern. In 2023, an estimated 260,000 women died from pregnancy-related causes [1] and 1.9 million babies were stillborn [2]; in 2024, 2.3 million newborns died in the first month of life [3]. The highest burden falls on low- and middle-income countries (LMICs). Guatemala has the fifth-highest neonatal mortality rate in Latin America, with Indigenous communities most affected [4]. High-income countries are not exempt; the United States has the highest maternal mortality rate among them, with 22 deaths per 100,000 live births in 2022, at least twice the rate of most other high-income countries [5].

Accurate gestational age (GA) is a foundation of prenatal care. It informs the timing and interpretation of screening tests, the assessment of fetal growth, the management of preterm birth, the scheduling of delivery, and many other clinical decisions [6]. In high-resource settings, GA is commonly established by an early ultrasound examination. In many LMICs, however, ultrasound equipment and trained sonographers are scarce, and pregnant individuals often first present for care later in pregnancy, when accurate dating is more difficult. In the absence of ultrasound, GA is usually estimated from the reported date of the last menstrual period, which is often uncertain and can lead to substantial errors and misclassification [7].

Low-cost handheld one-dimensional Doppler ultrasound (1D-DUS) devices offer a potential complementary approach. 1D-DUS is a non-invasive, inexpensive and simple method for monitoring fetal cardiac activity [8], and assessment of the fetal heart is a component of antenatal fetal health surveillance recommended by obstetrical societies, particularly for pregnancies with risk factors [9]. The Doppler transducer can easily be connected to a smartphone for recording and processing, which has motivated its use in mobile-health (mHealth) systems for risk screening in low-resource settings, where community health workers and traditional birth attendants can be trained to use it [10, 11, 12].

The recorded signal also carries information about fetal development. The transducer transmits ultrasound waves and receives their reflections from the fetal heart, so that blood flow and the motion of the cardiac walls and valves are captured and can be distinguished by their different velocities. Fetal heart rate is influenced by the autonomic nervous system, which matures during pregnancy; fetal heart rate variability therefore evolves with gestation and provides an indirect indicator of gestational age [13]. Previous studies have shown that fetal heart rate variability metrics, which can also be reliably extracted from 1D-DUS signals [14, 15], can serve as discriminative features for assessing fetal development [16, 17, 18, 19, 20]. Beyond beat-to-beat timing,GA can be estimated directly from 1D-DUS recordings using machine learning [21, 22, 23]. However, the variable morphology of the 1D-DUS signal makes its processing and modeling challenging, and recordings acquired in the community vary in quality; automated methods have therefore been developed to assess recording quality, including in real time [24, 25, 26].

To accelerate research in this area, a curated database of fetal Doppler recordings with ultrasound-based reference GA, collected in two prospective cohorts, is released with this paper as the basis of the PhysioNet/Kaggle Challenge 2026–2027, a public competition on estimating GA in days from handheld 1D-DUS recordings. The paper describes how the data were collected and how recording quality was assessed, and then how the competition dataset was prepared, what it contains, and how submissions are evaluated.

## 2 Data Collection

Recordings were collected prospectively in two cohorts, in rural Guatemala and in Georgia, USA, following a common protocol. Participants with singleton pregnancies attended repeated study visits starting after 14 weeks of gestation, and at every visit fetal Doppler recordings were acquired with two handheld devices.

### Guatemala

The Guatemalan recordings come from a prospective observational study of artificial intelligence and low-cost Doppler ultrasound for the automated quantification of hypertension, pre-eclampsia and fetal growth restriction in rural Guatemala [27]. Each participant was scheduled for five study visits, and recordings were performed by clinicians. Data were collected from July 2024 to September 2026 from 613 participants.

### Georgia, USA

Each participant was scheduled for three study visits where recordings were performed by study staff. Data were collected from June 2024 to June 2026 from 124 participants.

### Recording devices

The two commercially available handheld 1D-DUS devices had transducer frequencies of 2.0 MHz and 3.3 MHz. The Doppler audio output was captured on a Google Pixel 6a smartphone and stored as uncompressed 16-bit PCM WAV files, at a sampling rate of 48 kHz. Because transducer frequency affects the spectral characteristics of the Doppler signal, the transducer frequency of each recording is provided with the data and may be used as an input.

### Reference gestational age

Reference GA was established by clinical ultrasound imaging using the Hadlock formula [28]. The GA at each study visit was derived from this reference and is provided in days.

### Ethics

The data were collected under protocols approved by the Institutional Review Boards of Emory University (Protocol 2025P013459) and Wuqu’ Kawoq *|* Maya Health Alliance (WK 2022 005). Participants provided informed consent for participation and for the research use and public sharing of de-identified study data.

## 3 Signal Quality Assessment

Recordings acquired in the community vary in quality because of probe positioning, loss of contact with the fetal heart, maternal signals, fetal or maternal movement and other interference. Each recording was therefore divided into consecutive 3.75-second segments, and every segment was labeled with a device-specific signal quality model [26] into one of five classes: *Good, Poor, Interference, Talking* or *Silent*. Each segment was converted to a Morlet wavelet scalogram (40 scales *×* 250 time steps) after resampling to 4 kHz and min–max normalization, and classified by a convolutional network with a recurrent layer and hierarchical attention. These labels were used to select the portion of each recording included in the database.

## 4 Kaggle Competition Dataset

The PhysioNet/Kaggle Challenge 2026/2027 provides two-minute recordings selected for good signal quality and standardized to a common format [29]. This section describes how that dataset was prepared, its composition, and how submissions are evaluated.

### 4.1 Data preparation

#### Recording selection

Recordings were eligible if they came from a singleton pregnancy with a reference GA and contained at least one two-minute window meeting the quality criteria below. For each recording, every two-minute window (32 consecutive 3.75-second segments) was evaluated. A window qualified if it contained at least 10 *Good* segments and no *Interference, Talking* or *Silent* segments; *Poor* segments were allowed. Excluding *Talking* also removes audio in which speech may be present.

#### Standardization

The recordings were captured in 16-bit PCM integer format. Each selected window was converted to 64-bit double precision floating point numbers and resampled from its original rate to 4 kHz with a polyphase resampler [30], which applies a fixed linear-phase FIR anti-aliasing filter with a 2 kHz cutoff (Figure 1). The resampled values were then cast back to 16-bit signed integers. Since the filter is linear phase with a unity energy gain, some samples can overshoot the range. Such samples were clipped to the maximum or minimum values. The file was then saved as a mono 16-bit PCM WAV file. Every file in the database therefore contains exactly 120 seconds (480,000 samples) of audio. Our signal quality metrics [26] were applied to the data before and after this standardization process and showed that there was no significant difference in data quality.

**Figure 1.**
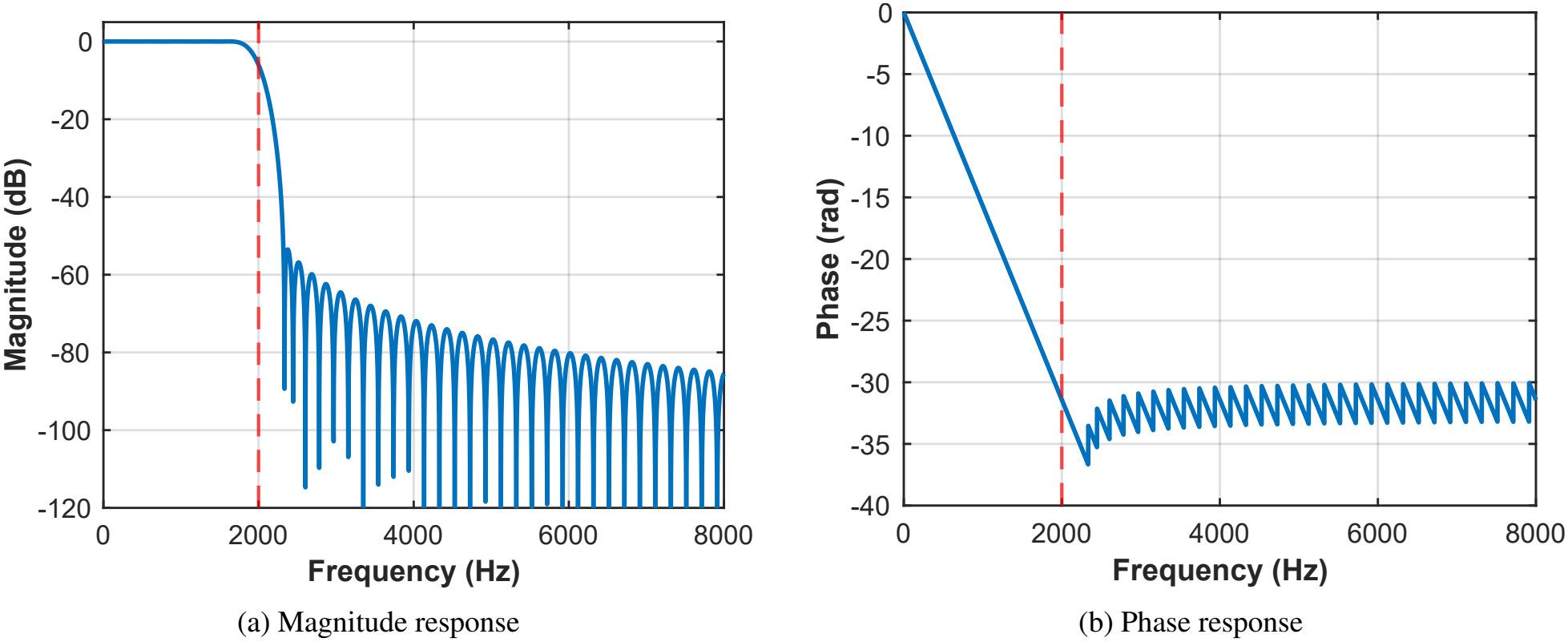
Magnitude and phase response of the linear-phase anti-aliasing filter used to resample the 48 kHz recordings to 4 kHz. The dashed line marks the 2 kHz cutoff of the antialiasing filter (at the Nyquist frequency of the downsampled data).

### 4.2 Dataset description

The data are divided at the pregnancy level into a public training set and a hidden test set, so models are evaluated on pregnancies not seen during training. The training set contains 2,660 recordings from 515 pregnancies, an average of 5.2 recordings per pregnancy taken at intervals between months 4 and 9 of the pregnancy. A total of 2,423 recordings from 429 pregnancies in Guatemala and 237 recordings from 86 pregnancies in Georgia were used. The 3.3 MHz transducer was used for 1,630 recordings (61.3%) and the 2.0 MHz transducer for 1,030 (38.7%). The training recordings are accompanied by a CSV file with one row per recording, listing the recording identifier, the transducer frequency and the reference GA in days at the time of the recording.

The reference GA range from 100 to 261 days. Table 1 shows the number of recordings and pregnancies in each gestational month. Because pregnancies were recorded at several visits, a pregnancy can appear in more than one month, so the pregnancy counts across months add up to more than the total.

**Table 1:**
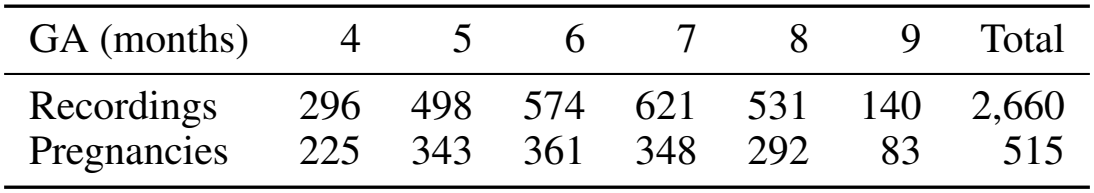
Recordings and pregnancies in the training set by gestational month.

| GA (months) | 4 | 5 | 6 | 7 | 8 | 9 | Total |
|---|---|---|---|---|---|---|---|
| Recordings | 296 | 498 | 574 | 621 | 531 | 140 | 2,660 |
| Pregnancies | 225 | 343 | 361 | 348 | 292 | 83 | 515 |

### 4.3 Competition task and evaluation

Participants estimate GA, in days, from a single 120-second fetal Doppler recording.

Accurate dating is most valuable earlier in pregnancy, when it informs the most decisions. Submissions are therefore scored with a normalized relative root mean squared error (NRRMSE), in which the squared error for each recording is weighted by the inverse square of its reference GA:

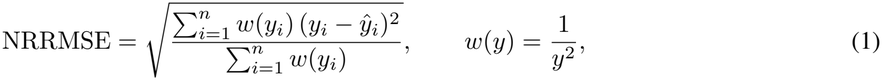

where *n* is the number of test recordings, and *y*_*i*_ and ŷ_*i*_ are the reference and estimated GA, respectively, of recording *i* in days. Because *w*(*y*_*i*_) (*y*_*i*_ −*ŷ*_*i*_)^2^ = ((*y*_*i*_ − *ŷ*_*i*_)*/y_i_*)^2^, each term in the numerator of (1) is the squared relative error of recording *i*, so an error of a given size counts more at earlier gestational ages: an error of 10 days at 100 days of gestation contributes about 6.8 times as much as the same error at 261 days. Squaring the relative errors before summing penalizes large errors proportionally more than small ones. Lower scores are better, and a submission where every estimated GA agrees with the reference GA has a NRRMSE of 0. The scoring code requires a GA estimate for every recording, and it accepts reference gestational ages between 60 and 300 days (inclusive); all reference gestational ages in the dataset lie within this range.

## 5 Discussion

There are several innovations in the design of the challenge. First, is the uniqueness and size of the data. This database is the first of its kind, representing a variety of 1D Doppler auscultations collected from two very different populations through the second and third trimesters. With almost 4,000 recordings and 700 pregnancies, collected from multiple frequency transducers, the database was designed to specifically address multiple questions in a low resource setting [31, 32, 33, 34, 27]. While the initial Kaggle competition focuses on GA estimation, the database is not limited to just this question. However, GA estimation provides an excellent starting point for building a framework for further analysis, requiring teams to consider data quality, origin of the data, transducer frequency behavior, and recording length.

In addition, we have designed a novel cost function to significantly increase the penalty on errors made earlier in gestation, when making errors is more costly clinically. (An unweighted metric would naturally overfit on over-represented ages and numerically larger gestational ages, making any predictive tool much less useful.) By ‘encouraging’ algorithms to perform better at earlier gestational ages, we increase the potential clinical utility of the algorithm.

## 6 Conclusion

This work represents a novel addition to the landscape of fetal monitoring. Several public and private cardiotocogram (CTG) databases exist, and much has been made of heart rate analysis. However, the CTG is a limited signal that reduces cardiac activity to a simple average. However, the underlying Doppler signal from which the CTG is often derived contains a rich depth of information, including blood flow velocity and direction, pressure differences (gradients) and arterial stiffness, for example. Until now, the raw Doppler data has been locked up in proprietary devices, with little innovation in the space, especially in fetal monitoring. Our new database is designed to change this and challenge the status quo. It also provides an example of how an inexpensive transducer can provide a wealth of information.

The database described in this article will evolve over time, with the addition of clinical data and outcomes, enriching the database. However, for now, to reduce bias in the competition, we have not provided this data.

## Data Availability

All data produced are available online at: https://www.kaggle.com/competitions/physionet-gestational-age-estimation

## Acknowledgments

This work was funded by the Eunice Kennedy Shriver National Institute of Child Health and Human Development (NICHD) under grant number 1R01HD110480 (AI-driven low-cost ultrasound for automated quantification of hypertension, preeclampsia, and IUGR), by the Fogarty International Center under grant number 1R21HD084114-01 (Mobile Health Intervention to Improve Perinatal Continuum of Care in Guatemala), and by a Google.org AI for the Global Goals Impact Challenge Award. The Challenge is also supported by the National Institute of Biomedical Imaging and Bioengineering (NIBIB), National Heart, Lung and Blood Institute (NHLBI), and NIH Office of the Director under NIH grant number R01EB030362. We are also grateful to Google and the Kaggle team for their support of the Challenge and the prize.

## Notes

### Competing Interest Statement

The authors have declared no competing interest.

### Author Declarations

The data were collected under protocols approved by the Institutional Review Boards of Emory University (Protocol 2025P013459) and Wuqu' Kawoq | Maya Health Alliance (WK 2022 005). Participants provided informed consent for participation and for the research use and public sharing of de-identified study data.

